# Active case finding detects earlier-stage tuberculosis among hard-to-reach people who smoke drugs

**DOI:** 10.64898/2026.11.28.26369140

**Authors:** N Niemand, TC Bouton, S Malatesta, V Overbeck, SJ Thomson, SE Weber, J Rooney, N Cesare, T Carney, D Theron, M Farhat, CR Horsburgh, LF White, RM Warren, KR Jacobson

**Author notes:** **Corresponding Author** Tara C. Bouton, Boston Medical Center, Section of Infectious Disease, 801 Massachusetts Ave, Room 2031, Boston, MA 02118. co-first author (N Niemand, TC Bouton). **Funding** National Institute of Allergy and Infectious Diseases (FAIN: R01AI147316 and R01AI119037 to KRJ, K23AI152930 to TCB).

## Abstract

**Introduction:** Early identification and treatment of tuberculosis (TB) disease are critical to reducing community transmission and improving outcomes.

**Methods:** We compared characteristics of people who smoke drugs (PWSD) with microbiologically confirmed TB (N=188) in Worcester South Africa: diagnosed through passive case finding (PCF; self-referral, N=134) or active case finding (ACF; respondent-driven peer recruitment, N=54). Descriptive statistics and adjusted regression models compared participant characteristics, smear grade, culture time-to-positivity (TTP), and radiographic disease burden by approach.

**Results:** Participants were predominantly male (N=151, 80.3%), unemployed (N=156, 83.0%), and previously imprisoned (N=115, 61.2%). Compared with PCF, ACF participants were more likely to have a history of imprisonment (adjusted odds ratio [aOR] 7.94, 95%CI 2.97, 21.33), have less education (aOR 0.35, 95%CI 0.16, 0.75), and were less underweight (aOR 0.34, 95%CI 0.16, 0.73). ACF participants were 88% less likely smear positive (aOR 0.12, 95%CI 0.05, 0.28, p<0.01), had 1.43 days longer culture TTP (exp[beta] 1.43, 95%CI 1.21,1.7, p<0.01), and 39% lower percent lung involvement (beta -0.39, 95%CI -0.73,-0.04, p=0.03).

**Conclusion:** ACF can identify early, subclinical TB among vulnerable populations such as PWSD, who might otherwise delay care. By reaching different subpopulations and earlier than PCF, ACF could reduce transmission among hard-to-reach groups.

## Background

Despite improvements in tuberculosis (TB) case notification, progress toward the World Health Organization End TB goals is hindered by diagnostic delays and undiagnosed disease.^1^ Most people with TB are diagnosed after seeking care for symptoms, a process called passive case finding (PCF), which can miss subclinical disease. Modeling suggests that undiagnosed, asymptomatic TB and delayed care-seeking contribute substantially to transmission,^4^ while prevalence surveys show that more than half of people with TB disease do not seek care because their symptoms are mild or absent.^2,5^ Active case finding (ACF), or systematic screening outside healthcare facilities^2^, can reach people with limited healthcare access or who do not recognize their symptoms.^2,3^

Reliance on symptom-driven presentation in PCF skews detection toward more advanced disease, leaving a substantial burden of subclinical TB undiagnosed.^5^ Community screening ACF efforts have reduced TB prevalence in some high-burden settings,^6,7^ while symptom-based approaches have not.^8^ Evaluating ACF approaches that identify TB at lower disease burden is important. ACF-identified TB has been associated with fewer symptoms^11^ and lower smear grade than TB diagnosed in clinic^12,13^, however these characteristics are understudied in people who smoke drugs (PWSD).

People who use drugs are considered a key population for TB elimination, often facing multiple TB disease risks including tobacco and alcohol use, unstable housing, malnutrition, and incarceration.^9,10^ Research has largely focused on people who inject drugs, leaving limited evidence about PWSD, a common pattern in South Africa and many low- and middle-income countries. Sharing smoking equipment and using drugs in poorly ventilated spaces may facilitate transmission,^10^ while overlapping symptoms of TB and smoked-drug use may delay diagnosis. Respondent-driven sampling (RDS), which uses peer-to-peer recruitment through social networks, has successfully reached vulnerable populations, including people living with HIV, for research and clinical care.

We compared sociodemographic characteristics and indicators of pulmonary TB disease burden among PWSD identified through community ACF using RDS and clinic-based PCF in Worcester, South Africa.^14^

## Methods

### Study Cohorts, Design, and Participants

We compare data from two longitudinal observational studies in Worcester, South Africa, where TB incidence is estimated at 876 per 100,000^15^ and HIV prevalence at 10.1%.^16^ From 2017 – 2023, the “Tuberculosis Treatment and Alcohol Use Study (TRUST)”^14^ enrolled participants initiating drug-susceptible TB treatment at local clinics through PCF. From 2021-2023, the “Transmission Of Tuberculosis Among illicit drug use Linkages (TOTAL)” study used RDS for ACF, recruiting PWSD and screen them for TB and HIV.^17^ Both studies were approved by the Stellenbosch University Health Research Ethics Committee and the Boston Medical Center Institutional Review Board; TRUST was also approved by the South African Medical Research Council Health Research Ethics Committee.

Here we included only participants with microbiologic confirmation of *Mycobacterium tuberculosis* (*Mtb*) disease (defined as those with 1. culturable TB, 2. GeneXpert Ultra *Mtb* detected and no prior TB, or 3. GeneXpert Ultra trace *Mtb* detected and living with HIV), who were untreated or initiated TB treatment on enrollment day. ACF participants reported methamphetamine (Tik) and/or Methaqualone (Mandrax) use, confirmed by urinalysis. PCF participants reported use in the last 30 days or had a positive urine screen and reported ever using either substance. The latter criterion allowed inclusion of PCF participants whose illness may have interrupted recent use. We excluded participants with MDR-TB and used only the first enrollment for those co-enrolled or re-enrolled. Participants were aged ≥ 15 years, resided locally, and provided written informed consent.

### Procedures

Interviewer-administered questionnaires collected sociodemographic data, including sex at birth, age, race, employment, education, and incarceration history. Medical records provided clinical data on the current TB episode (PCF only), HIV status, prior TB, comorbidities, and medical history. ACF staff screened participants for TB symptoms before diagnosis, while PCF symptom data were collected after clinic-based TB diagnosis. Symptomatic TB was defined as any cough, fever, night sweats, or weight loss and asymptomatic TB was defined as experiencing none of these symptoms.

Accepted cutoffs were used for the validated instruments assessing TB comorbidities in both studies.^14,17^ Moderate-to-severe hunger was defined as a Household Hunger Scale score of 2-6 and high depression risk was defined as a Center for Epidemiological Studies Depression Scale score ≥16. Unhealthy alcohol use was identified with scores on the WHO Alcohol, Smoking, and Other Substance Involvement Screening Tool score >11 in ACF or an Alcohol Use Disorders Identification Test score ≥8 in PCF. Current tobacco use was self-reported. Current smoked-substance use was defined as self-reported current use and/or a positive urine drug screen for cannabis, methamphetamine, or methaqualone. Body mass index (BMI) categories were severely underweight (<16.4), underweight (16.4-18.5), normal weight (18.5-24.9), overweight/obese (≥25). ACF conducted rapid HIV testing; PCF abstracted HIV results from clinical care. For participants with prior TB, the number of previous TB episodes was self-reported and verified in medical records; the outcome of the most recent episode was also abstracted.

Expectorated sputum (induced in ACF) was collected for smear microscopy and *Mtb* culture. ACF collected an additional specimen for GeneXpert Ultra; PCF used clinic GeneXpert MTB/RIF results. Decontaminated specimens underwent Zeihl Neelsen smear microscopy and grading for acid-fast bacilli (AFB). *Mtb* was cultured in Mycobacteria Growth Indicator Tubes 960; time to positivity (TTP) was recorded in days for uncontaminated cultures. Contamination was assessed by smear microscopy, blood agar culture, and Capilia TB assay; a second isolate was used in the TTP analysis when available.

Chest radiographs were obtained except when participants were pregnant and read by three physicians for cavitary disease and TB-consistent abnormalities. Percent lung involvement (PLI) was estimated using machine learning^18^ and manual reads from the NIAID TB Portals program; manual reads were prioritized when both were available.

### Statistical analysis

We compared participant characteristics between case-finding approaches using Kruskal Wallis or Chi Square Tests as appropriate. Multivariable logistic regression assessed characteristics associated with ACF vs PCF. We evaluated associations between case-finding approach and TB disease burden using multivariable logistic regression for smear positivity, log transformed linear regression for time to positivity (days) among culture positive participants, and a beta regression for PLI.

Models included age and sex at birth and candidate covariates associated with the outcome in bivariate analysis (p<0.20), using forward stepwise inclusion. Final models were selected by Akaike information criterion (AIC); logistic models also considered the concordance statistic. Analyses used R (version 4.2.2) with significance set at 0.05. Missing observations were excluded from relevant analyses. Figures were prepared in GraphPad Prism version 8.0.1.

## Results

### Participants characteristics

A total of 188 PWSD with microbiologically confirmed pulmonary TB were included in the analysis: 134 PWSD were recruited using the PCF approach, and 54 through an ACF approach. The ACF approach screened 750 PWSD and identified 72 (10.5%, RDS weighted) individuals with prevalent TB. Of the 72, 59 (81.9%) had undiagnosed microbiologically confirmed TB at enrollment,^19^ of whom 54 met criteria for this analysis. Participants were predominantly male (80.3%, N=151), of mixed ancestry (94.1%, N=177) with high levels of unemployment (83.0%, N=156), and median age was 36 (IQR 29, 41) across both enrollment strategies (Table 1).

**Table 1.** Comparison of socio-demographic and behavioral characteristics, past medical history, and clinical characteristics between individuals diagnosed with tuberculosis through ACF or PCF. Data are presented as counts and percentages unless otherwise specified. Statistical comparisons were made using Chi-squared or Kruskal-Wallis tests as appropriate.

|  | Total (N=188)<br>N (%) | ACF (N=54) | PCF (N=134) | p value |
|---|---|---|---|---|
| **Age, years,** median (Q1, Q3) | 36 (29, 41) | 36 (30, 41) | 35 (28, 43) | 0.69 |
| **Male (assigned at birth)** | 151 (80.3%) | 41 (75.9%) | 110 (82.1%) | 0.34 |
| **Race/ethnicity** |  |  |  | 0.06 |
| Mixed Ancestry | 177 (94.1%) | 49 (90.7%) | 128 (95.5%) |  |
| Black African | 8 (4.3%) | 5 (9.3%) | 3 (2.2%) |  |
| Other | 3 (1.6%) | 0 (0.0%) | 3 (2.2%) |  |
| **Current living situation** |  |  |  | 0.76 |
| Formal | 125 (66.5%) | 35 (64.8%) | 90 (67.2%) |  |
| Informal/No Fixed Residence | 63 (33.5%) | 19 (35.2%) | 44 (32.8%) |  |
| **Imprisoned, ever** | 115 (61.2%) | 47 (87.0%) | 68 (50.7%) | < 0.01 |
| **Unemployed** | 156 (83.0%) | 48 (88.9%) | 108 (80.6%) | 0.17 |
| **Education, ≥9<sup>th</sup> grade** | 101 (53.7%) | 20 (37.0%) | 81 (60.4%) | <0.01 |
| **Household Hunger (Moderate-Severe)** | 84 (44.7%) | 26 (48.1%) | 58 (43.3%) | 0.54 |
| **High risk of depression** | 129 (68.6%) | 33 (61.1%) | 96 (71.6%) | 0.16 |
| **Unhealthy Alcohol Use** | 48 (25.5%) | 11 (20.4%) | 37 (27.6%) | 0.30 |
| **Tobacco Use** | 150 (79.8%) | 46 (85.2%) | 104 (77.6%) | 0.24 |
| **Methamphetamine Use** | 163 (86.7%) | 49 (90.7%) | 114 (85.1%) | 0.30 |
| **Methaqualone Use** | 179 (95.2%) | 51 (94.4%) | 128 (95.5%) | 0.75 |
| **Cannabis Use** | 146 (77.7%) | 23 (42.6%) | 123 (91.8%) | < 0.01 |
| **Diabetes** | 3 (1.6%) | 2 (3.7%) | 1 (0.7%) | 0.14 |
| **Living with HIV** | 54 (28.7%) | 16 (29.6%) | 38 (28.4%) | 0.86 |
| **Previous Tuberculosis** | 72 (38.3%) | 20 (37.0%) | 52 (38.8%) | 0.82 |
| **Most recent previous TB outcome (N=69)** |  |  |  | 0.54 |
| Cured | 17 (24.6%) | 5 (25.0%) | 12 (24.5%) |  |
| Treatment completed | 30 (43.5%) | 11 (55.0%) | 19 (38.8%) |  |
| Loss to follow-up | 12 (17.4%) | 2 (10.0%) | 10 (20.4%) |  |
| Not available | 10 (14.5%) | 2 (10.0%) | 8 (16.3%) |  |
| **BMI (N=187)** |  |  |  | 0.01 |
| Underweight/Severely Underweight | 124 (66.3%) | 27 (50.9%) | 97 (72.4%) |  |
| Normal Weight/Overweight/Obese | 63 (33.7%) | 26 (49.1%) | 37 (27.6%) |  |
| **Symptomatic at diagnosis** | 155 (82.4%) | 22 (40.7%) | 133 (99.3%) | < 0.01 |
| **Duration of longest symptom, days (median; Q1, Q3; N=149)** | 30 (21, 60) | 14 (5, 30) | 30 (21, 60) | 0.03 |
| **Culture Positive for Mtb** | 167 (88.8%) | 47 (87.0%) | 120 (89.6%) | 0.62 |
| **Smear Positive (N=187)** | 120 (64.2%) | 16 (30.2%) | 104 (77.6%) | < 0.01 |
| **TTP, days (median; Q1, Q3) (N=167)** | 7 (5, 10) | 10 (7, 16) | 6 (5, 9) | < 0.01 |
| **Average Xpert Ultra Ct probe values (median; Q1, Q3) (N=137)** | 21 (20, 26) | 24 (20, 28) | 21 (20, 23) | <0.01 |
| **Chest X-Ray Finding (N=181)** |  |  |  | 0.06 |
| Normal | 4 (2.2%) | 3 (6.1%) | 1 (0.8%) |  |
| Abnormal - not compatible with TB | 13 (7.2%) | 5 (10.2%) | 8 (6.1%) |  |
| Abnormal - may be compatible with TB | 27 (14.9%) | 4 (8.2%) | 23 (17.4%) |  |
| Abnormal - highly suggestive of TB | 137 (75.7%) | 37 (75.5%) | 100 (75.8%) |  |
| **Cavitation (N=178)** | 121 (68.0%) | 30 (62.5%) | 91 (70.0%) | 0.34 |
| **Percent Lung Involved (median; Q1, Q3) (N=177)** | 23 (12, 41) | 14 (5, 22) | 29 (16, 43) | <0.01 |

Individuals identified through ACF were more likely to have a history of imprisonment (87.0% vs. 50.7%, p < 0.01) and less likely to have completed at least 9th grade education (60.4% vs. 37.0%, p<0.01) than those identified through PCF. Cannabis use was significantly less prevalent in the ACF group (42.6% vs. 91.8%, p < 0.01) compared to PCF. No significant difference between groups was observed in HIV status or TB history.

### Clinical and Microbiological Differences

Differences in TB disease presentation were observed (Table 1). At TB screening, 40.7% of ACF participants were symptomatic compared to 99.3% in the PCF group (p < 0.01). PCF participants were overwhelmingly symptomatic, with 30.6% reporting all four TB symptoms at diagnosis (Figure 1a). Among those who were symptomatic, symptom duration was significantly shorter in the ACF group (median 14 days vs 30 days, p = 0.03). Participants identified through the ACF approach were also less likely to be underweight or severely underweight (50.9% vs. 72.4%, p = 0.01).

**Figure 1.**
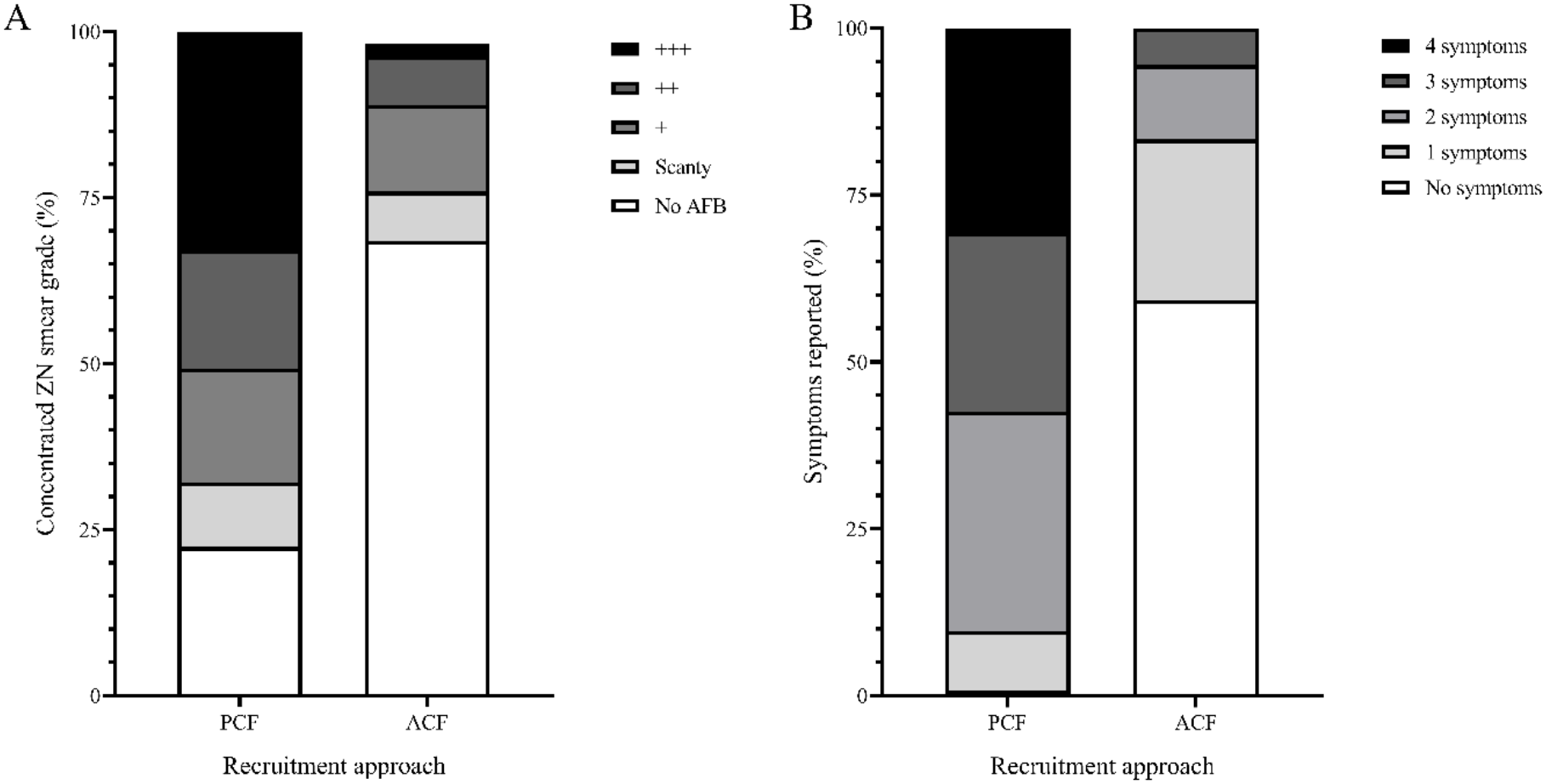
Distribution of sputum smear grade (A) and number of reported TB symptoms using the WHO four-symptom screen (B) at the time of diagnosis among participants diagnosed via passive case finding (PCF) and active case finding (ACF).

ACF participants were more likely to be smear-negative or have scanty smears, suggesting early TB disease or subclinical TB, while PCF participants show a higher proportion of high smear grades (2+ and 3+), indicating a greater bacterial burden at diagnosis (Figure 1b). ACF participants had lower bacterial burden than PCF participants. Compared to PCF participants, they were less likely to be smear-positive for AFB (30.2% vs. 77.6%, p < 0.01) with a longer TTP (median 10 days vs. 6 days, p < 0.01).

Chest radiograph findings show no significant difference in cavitation between groups (62.5% ACF vs. 70.0% PCF, p = 0.34). However, the ACF group had a significantly lower percent lung involved on chest radiography (a median of 14% in ACF vs 29% in PCF, p < 0.01).

### Predictors of Case-Finding Approach

After adjusting for age, sex at birth, HIV, alcohol use, history of imprisonment, education level, unemployment, depression, and BMI, a multivariable logistic regression model identified several factors independently associated with the likelihood of being diagnosed through ACF versus PCF (Supplemental Table 1). Individuals who have been imprisoned were significantly more likely to be identified through ACF (aOR 7.94, 95% CI 2.97–21.33, p < 0.01) compared to PCF. Individuals identified through ACF were less likely to have completed more than a 9^th^ grade education (aOR 0.35, 95% CI 0.16–0.75, p = 0.01) and to be male (aOR 0.27, 95% CI 0.10-0.76, p=0.01). Furthermore, the ACF approach was associated with lower risk of being underweight or severely underweight at diagnosis (aOR 0.34, 95% CI 0.16–0.73, p = 0.01).

### Bacterial and Radiologic Disease Burden

Assessing predictors of smear positivity (Table 2), individuals diagnosed through ACF were 88% less likely to be smear-positive compared to those diagnosed through PCF (aOR 0.12, 95% CI 0.05–0.28, p < 0.01), adjusting for age, sex, HIV status, history of imprisonment, and BMI. After adjusting for age, sex, HIV status, alcohol use risk, depression, and BMI, individuals diagnosed through ACF have a 1.43 days longer TTP (Table 3, exp(beta) 1.43, 95% CI -0.53--0.16, p<0.01). Similarly, PLI was 39% lower in individuals diagnosed through ACF holding all other factors constant and adjusting for age, sex assigned at birth, HIV status, history of imprisonment, living in informal housing, depression, and BMI (Table 4, beta -0.39, 95% CI -0.73,-0.04, p = 0.03).

**Table 2.** Multivariable logistic regression model evaluating predictors of smear positivity among individuals with microbiologically confirmed TB. Odds ratios (OR) and 95% confidence intervals (CI) are adjusted for age, sex, HIV status, history of imprisonment, and body mass index, N=186 with 2 observations removed due to missingness.

| **Characteristic** | **OR**<sup>*1*</sup> | **95% CI**<sup>*2*</sup> | **p-value** |
|---|---|---|---|
| Active case finding | 0.12 | 0.05,0.28 | <0.01 |
| Age (years) | 0.97 | 0.93,1 | 0.07 |
| Male (assigned at birth) | 2.88 | 1.15,7.24 | 0.02 |
| Living with HIV | 0.44 | 0.2,0.98 | 0.04 |
| Imprisoned, ever | 1.19 | 0.53,2.69 | 0.68 |
| Underweight/Severely underweight | 2.55 | 1.21,5.37 | 0.01 |

<sup>*1*</sup>OR = Odds Ratio
<sup>*2*</sup>CI = Confidence Interval

**Table 3.** Log-transformed linear model evaluating predictors of time to positivity (days) of *Mycobacterium tuberculosis* cultures among individuals with culture confirmed TB. Beta and 95% confidence intervals (CI) are adjusted for age, sex, HIV status, alcohol use risk, depression, and body mass index, N=167 with 21 observations removed due to negative baseline culture.

| **Characteristic** | **Beta** | **Exp(Beta)** | **95% CI<sup>1</sup>** | **p-value** |
|---|---|---|---|---|
| Active case finding | 0.36 | 1.43 | 1.21,1.7 | <0.01 |
| Age (years) | 0.01 | 1.01 | 1,1.01 | 0.16 |
| Male (assigned at birth) | -0.15 | 0.86 | 0.7,1.04 | 0.13 |
| Living with HIV | 0.17 | 1.18 | 1,1.4 | 0.06 |
| Unhealthy alcohol use | 0.13 | 1.13 | 0.96,1.34 | 0.14 |
| High Risk of Depression | -0.10 | 0.90 | 0.76,1.06 | 0.22 |
| Underweight/Severely underweight | -0.18 | 0.83 | 0.7,0.98 | 0.03 |

*<sup>1</sup>*CI = Confidence Interval for exponentiated beta

**Table 4.** Beta regression model evaluating predictors of percent lung involved (PLI) on chest radiograph at diagnosis. Beta and 95% confidence intervals (CI) are adjusted for age, sex, HIV status, history of imprisonment, formal vs informal housing, depression, and body mass index, N=176 with 12 observations removed due to missingness.

| **Characteristic** | **Beta** | **95% CI<sup>1</sup>** | **p-value** |
|---|---|---|---|
| Active case finding | -0.39 | -0.73,-0.04 | 0.03 |
| Age (years) | -0.02 | -0.03,0.00 | 0.03 |
| Male (assigned at birth) | 0.12 | -0.23,0.48 | 0.50 |
| Living with HIV | -0.50 | -0.81,-0.18 | 0.00 |
| Imprisoned, ever | -0.13 | -0.43,0.16 | 0.38 |
| Living in Formal rather than informal housing | 0.43 | 0.14,0.72 | 0.00 |
| High Risk of Depression | 0.04 | -0.26,0.34 | 0.79 |
| Underweight/Severely underweight | 0.22 | -0.07,0.52 | 0.13 |

*<sup>1</sup>*CI = Confidence Interval

## Discussion

Comparing two cohorts of PWSD diagnosed with TB through ACF (N=54) versus PCF (N=134), we found that those reached via ACF had lower disease burden at diagnosis and fewer symptoms (Figure 1). In adjusted models, PWSD found through ACF had lower TB disease burden, as they were less likely to be smear positive (aOR 0.12, 95% CI 0.05–0.28), had longer TTP of diagnostic sputum isolates (exp(beta) 1.43, 95% CI -0.53--0.16), and had lower PLI (beta -0.39, 95% CI -0.73, -0.04, p = 0.03). These findings demonstrate the value of earlier detection in PWSD, a high-risk population who often delay accessing care. While prior studies have shown mixed effects of community-level ACF on TB prevalence,^6,8,20–22^ our findings highlight that an ACF approach can successfully engage minimally symptomatic individuals who might otherwise not present to care. This is especially relevant for PWSD, a vulnerable population known to delay seeking access to healthcare. Our prior work has shown that individuals identified through RDS can be diagnosed (with a 10% test positivity rate)^19^ and effectively linked to TB treatment, even in the absence of significant symptoms,^23^ underscoring the potential of ACF to interrupt transmission. The prospect for ACF to interrupt the transmission chains by identifying individuals before they become highly infectious, has been supported by prior studies showing an association between ACF and negative sputum smear.^12,13,24,25^ By identifying TB earlier in its clinical course, ACF has the potential to reduce transmission at the community level and reduce post TB lung disease at the individual level.

Our findings suggest that ACF, particularly when implemented through RDS, can engage individuals who are less likely to access formal healthcare systems due to stigma, mistrust, or structural barriers. Among PWSD, we found those with a history of incarceration were eight times more likely to be diagnosed via ACF, while higher educational attainment was associated with diagnosis through PCF. Similar associations between lower levels of education and TB diagnosis through ACF have been reported in India^12^ and South Africa.^26^ However, most prior studies have relied on comparisons with routine programmatic data, limiting the ability to evaluate differences in social and behavioral characteristics. Although randomized control trials of community-based ACF techniques exist,^6,8,20–22^ they have largely focused on the impact on TB prevalence rather than the characteristics of identified individuals. In contrast, our findings demonstrate that among PWSD, a population underreached by TB screening, ACF identifies individuals with distinct characteristics compared to those who present for care, highlighting its value as a TB elimination tool for detecting otherwise undiagnosed disease.

Addressing the long-term sequelae of TB disease, including Post-Tuberculosis Lung Disease, has gained recognition. Individuals with less extensive lung involvement on chest imaging at treatment initiation are less likely to go on to develop residual impaired lung function.^27,28^ After adjusting for co-variates, we found people with TB found through ACF had 34 percent less lung involvement on chest radiographs at diagnosis than those identified via PCF. This trend towards less severe chest radiograph at diagnosis among people with TB found through ACF has been supported by other studies^24,29^, as have our findings of shorter symptom duration^25^ or less symptomatic TB disease^29,30^. For PWSD, who are already exposed to one of the potential drivers of post TB lung disease impairment through their substance use,^28^ shifting TB diagnosis earlier through ACF could impact post-TB disability.

This analysis does have limitations, including studying this population in only one community, which might limit generalizability. By focusing on PWSD, we may have introduced bias due to delayed presentation to care from stigma or lack of symptom awareness, which may further reduce the generalizability of the result. Differences in the patterns of smoked drug use between the two groups were not explored and may have impacted the degree of stigma experienced between groups. In this care setting, the PCF testing algorithm relied heavily on symptoms whereas other clinical settings may have differing screening algorithms that could result in earlier case detection, though still unlikely to match that of community-based ACF.

## Conclusion

The odds of being smear positive were 7 times lower in the ACF group. These findings, together with lower disease burden on imaging and bacterial burden on culture, indicate that individuals with TB identified in the community have less advanced disease than those presenting to healthcare facilities. By reaching key populations such as PWSD, including a subpopulation who are less likely to come to clinical settings due to lower education and prior incarceration, ACF identifies TB earlier. Earlier diagnosis through ACF has the potential to reduce long-term morbidity and mortality and to interrupt community transmission, especially in high-burden TB countries. While ACF can be resource-intensive, targeted ACF strategies like RDS can be highly effective in engaging hard-to-reach populations and should be considered as part of comprehensive TB control efforts

## Data Availability

Data can be made available upon request with appropriate ethical approvals.

## Acknowledgements

N Niemand^1^*, TC Bouton^2,3^*, S Malatesta^2^, V Overbeck^2^, SJ Thompson^2^, SE Weber^2,4^, J Rooney^2^, N Cesare,^3^ T Carney^5,6,7^, D Theron^8^, M Farhat^9^, CR Horsburgh^2,3,10^, LF White^11^, RM Warren^1^, KR Jacobson Conceptualization: NN, TCB, SM, KRJ, Data curation: SM, VO, SEW, JR, LFW, and NC, Formal analysis: NN, TCB, SM, VO, RMW, and KRJ, funding acquisition: MF, CRH, LFW, RMW, and KRJ, Investigation: all authors, Methodology: all authors, Project administration: all authors, Resources: all authors, Supervision: LFW, RMW, and KRJ, Validation: all authors, Visualization: NN, SM, and NC, Writing: all authors.

The authors would like to acknowledge the contribution of the TRUST and TOTAL study teams and our study participants.

---

**Supplemental Table 1:** Multivariable logistic regression model assessing factors associated with being diagnosed through active case finding (ACF) versus passive case finding (PCF). Odds ratios (OR) and 95% confidence intervals (CI) are adjusted for age, sex, HIV status, alcohol use risk, history of imprisonment, education level, unemployment, depression, and body mass index, N=187 with 1 observation removed due to missingness.

| **Characteristic** | **OR**<sup>*1*</sup> | **95% CI**<sup>*2*</sup> | **p-value** |
|---|---|---|---|
| Age (years) | 1.01 | 0.97,1.05 | 0.55 |
| Male (assigned at birth) | 0.27 | 0.1,0.76 | 0.01 |
| Living with HIV | 0.70 | 0.3,1.68 | 0.43 |
| Unhealthy Alcohol Use | 0.49 | 0.21,1.19 | 0.11 |
| Imprisoned, ever | 7.94 | 2.97,21.33 | 0.00 |
| Education level (≥ 9th grade) | 0.35 | 0.16,0.75 | 0.01 |
| Unemployed | 2.20 | 0.7,6.89 | 0.17 |
| High Risk of Depression | 0.85 | 0.38,1.88 | 0.68 |
| Underweight/Severely underweight | 0.34 | 0.16,0.73 | 0.01 |

<sup>*1*</sup>OR = Odds Ratio,
<sup>*2*</sup>CI = Confidence Interval

